# Glucagon-Like Peptide-1 Receptor Agonists and Cardiovascular Outcomes for Patients with Heart Failure with Preserved Ejection Fraction: A Target Trial Emulation Study

**DOI:** 10.64898/2026.12.17.26370820

**Authors:** Cheryl Kalapura, Jiwon Shin, Robert J. Mentz, Stephen J. Greene, Brian Mac Grory, Fan Li, Emily O’Brien, Jay B. Lusk

## Abstract

**Objective:** To determine the association between GLP-1 RA prescription and cardiovascular outcomes for patients with heart failure with preserved ejection fraction (HFpEF).

**Design:** Target trial emulation study, emulating hypothetical open-label pragmatic controlled trials of first prescription of GLP-1 RA versus first prescription of active antiglycemic (sodium-glucose cotransporter-2 inhibitors [SGLT2i]) or antiobesity (naltrexone-bupropion [NB]) comparators and inactive antiglycemic (dipeptidyl peptidase-4 inhibitors [DPP-4i]) or antiobesity (phentermine-topiramate [PT]) and comparators.

**Setting:** Nationwide US study in Truveta electronic health record data.

**Participants:** Patients with HFpEF with either diabetes mellitus or obesity without diabetes mellitus.

**Main Outcome Measures:** The primary endpoint was the time to first occurrence of composite endpoint consisting of heart failure hospitalization, urgent heart failure visit, or CV death. Propensity score overlap weighting was used to balance patient characteristics.

**Results:** In total, 265,917 patients with HFpEF and diabetes mellitus were included in the diabetes cohort, of whom 91,227 were prescribed GLP-1 RA, 124,663 were prescribed SGLT2i, and 50,027 were prescribed DPP-4i. Overall, 133,327 patients with HFpEF were included in the obesity cohort, of whom 58,645 were prescribed a GLP-1 RA, 48,791 were prescribed NB, and 25,891 were prescribed PT. In the population of HFpEF patients receiving GLP-1 RA or other diabetes medications in the context of diabetes management, GLP-1 RA therapies were associated with a lower hazard of a heart failure related event compared to SGLT2 inhibitors and DPP-4 inhibitors. Similarly, in patients with HFpEF receiving a GLP-1 RA or a second-generation antiobesity medication in the context of obesity management, GLP-1 RA therapies were associated with lower hazards of a heart failure related event compared with NB and PT.

**Conclusions:** Prescription of GLP-1 RA therapies in HFpEF was associated with lower rates of worsening heart failure events and cardiovascular death in the context of both obesity and diabetes management, which aligns with evidence from randomized trials with more restricted patient populations.

**Key Points:** *Question:* How do GLP-1 RAs compare to other guideline-directed medical therapy for diabetes and obesity management in heart failure patients?

*Findings:* In this target trial emulation observational trial, GLP-1 RAs were associated with lower hazards of heart failure related events in comparison to SGLT2i and DPP-4i in the diabetes cohort. Similarly in the obesity cohort, GLP-1 RAs had lower hazards of heart failure related events in comparison to NB and PT.

*Meaning:* Prescriptions of GLP-1 RA in the context of diabetes or obesity management in heart failure patients is associated with lower rates of worsening heart failure and cardiovascular death.

## INTRODUCTION

Glucagon-like peptide 1 receptor agonists (GLP-1 RAs) are increasingly used for cardiovascular risk reduction as well as for the management of diabetes mellitus and obesity. Emerging evidence from clinical trials suggest that GLP-1 RAs improve symptoms, physical function, and potentially reduce hospitalization among patients with heart failure with mildy reduced ejection fraction (HFmrEF) or preserved ejection fraction (HFpEF).^1–4^ However, the effectiveness of GLP-1 RAs among patients with HFpEF in routine clinical practice, particularly in comparison to other anti-diabetic (ADM) or anti-obesity medications (AOM) patients may receive for these comorbidities, is not well understood. Krüger et al recently evaluated the real-world effectiveness of GLP-1 RAs in heart failure.^5^ This study did not specifically evaluate the role of GLP-1 RAs in comparison to guideline-based active comparators for diabetes (sodium glucose cotransporter-2 inhibitors [SGLT2i]) or obesity (second-generation antiobesity medications such as naltrexone-bupropion) in patients with HFmEF and HFpEF.

Using a nationwide database of electronic health records linked to extracted echocardiography report information to determine ejection fraction, our study aims to evaluate the association between GLP-1 RA use and clinical outcomes in patients with HFmrEF and HFpEF, including mortality, hospitalizations, and cardiovascular-kidney-metabolic syndrome multimorbidity, stratified by primary qualifying medical comorbidity for GLP-1 RA use (obesity and type 2 diabetes mellitus).

## METHODS

### Data Sharing Statement

Because of the nature of the data collected for this study, requests to access the dataset from qualified researchers trained in human subject confidentiality protocols may be sent to Truveta.

### Study Design

This was a retrospective, observational cohort study using a new-user target trial emulation design according to a pre-specified statistical analysis plan (**Supplemental Material**).

### Data Source

Data were obtained from Truveta, which maintains a large, nationwide database of electronic health records from a network of US healthcare systems. The data include structured, harmonized data from sources including patient demographic information, vital signs, laboratory measurements, diagnosis codes from encounters, prescription drug requests, procedures, echocardiographic data, and linked data on social drivers of health (via linkage with LexisNexis).^6^

### Ethical Approval and Reporting

This study was determined exempt from institutional review board approval by the Duke University Institutional Review Board. The study was reported according to the Reporting of studies Conducted using Observational Routinely collected health Data (RECORD) statement and the Transparent Reporting of Observational Studies Emulating a Target Trial (TARGET) statement.

### Study Population

Inclusion criteria for the study were 1) age ≥ 18, 2) had continuous data availability for at least 2 years prior to the index date, 3) have established HFmrEF or HFpEF as evidence by left ventricular ejection fraction of ≥ 40%, 4) were prescribed any of the following: any glucagon-like peptide 1 receptor agonist (GLP-1 RA), sodium-glucose cotransporter-2 inhibitor (SGLT2i), dipeptidyl peptidase-4 inhibitors (DPP-4i), the combination of bupropion and naltrexone, or the combination of phentermine and topiramate, and 5) history of either type 2 diabetes mellitus or body mass index (BMI) ≥ 27 kg/m^2^. Patients were divided into cohorts for antidiabetes medications and antiobesity medications as reflected in **eFigure 1** with the appropriate inclusion and exclusion criterion. The left ventricular ejection fraction cutoff for inclusion was determined based on criteria for HFpEF and HFmrEF phenotypes that were included in the randomized control trial designs that were emulated in this study as described in the pre-specified statistical analysis plan (**Supplemental Material)**. Diabetes mellitus was defined with a type 2 diabetes mellitus diagnostic codes, or hemoglobin A1c (HbA1c) of 6.5% or more.

### Exposures

The primary exposure was GLP-1 RA prescription. In the antiobesity medication cohort, GLP-1 RA prescriptions included liraglutide, semaglutide, and tirzepatide as these medications have been approved for the management of obesity without diabetes mellitus. In the antidiabetes medication cohort, GLP-1 RAs included the above medications as well as exenatide and dulaglutide. The primary active comparator for the diabetes population was SGLT2i, as it is class 1 guideline directed medical therapy for patients with heart failure with preserved ejection fraction for reduction in clinical events.^7–9^ Comparison with DPP-4i was pre-specified as an inactive comparator because of the negative heart failure findings indicated in prior studies^10^.

The primary active comparator for the obesity population was naltrexone-bupropion prescription. Comparisons with phentermine-topiramate were pre-specified as the secondary inactive comparator in the obesity cohort. The index date was determined as the date of first prescription of either antiobesity medication or antidiabetes medication in each comparison, to concord with the intention-to-treat principle and to minimize the risk of introducing immortal time bias. A schematic for determination of index date is shown in the statistical analysis plan (**Supplemental Material)**.

### End Points

The primary end point was a time to first occurrence of composite heart failure endpoint consisting of heart failure hospitalization, urgent heart failure visit, or CV death. Secondary clinical end points included all-cause mortality; an expanded composite cardiovascular endpoint consisting of cardiovascular death, non-fatal myocardial infarction, non-fatal stroke, coronary revascularization, or unstable angina requiring hospitalization; non-fatal stroke; coronary revascularization; heart failure hospitalization or urgent heart failure visit; hemoglobin A1c (HbA1c) ≥ 48 mmol/mol (6.5%); five-component composite nephropathy endpoint [onset of persistent macroalbuminuria (urine albumin creatinine ratio above 300 mg/g), persistent 50% reduction in estimated glomerular filtration rate (eGFR) compared with baseline, onset of persistent eGFR < 15 mL/min/1.73m^2^, initiation of chronic renal replacement therapy (dialysis or transplantation) or renal death]; time to HbA1c ≥ 39 mmol/mol (5.7%) among subjects with a screening HbA1c < 5.7%; and proportion of subjects with HbA1c < 5.7% at each visit where HbA1c was assessed for subjects with a screening HbA1c ≥ 5.7%.

### Statistical Analysis

#### Covariates

To account for baseline differences between patients prescribed GLP-1 RA versus non-GLP-1 RA antiobesity and antidiabetes medications, the following covariates were included when deriving propensity scores:

- Demographics (age, sex, race, and ethnicity)
- Clinical comorbidities (all individual components of the Elixhauser comorbidity index)
- Baseline laboratory measures [including HbA1c, LDL cholesterol, HDL cholesterol, total cholesterol, serum triglycerides, serum creatinine, aspartate aminotransferase (AST), alanine aminotransferase (ALT), white blood cell count, hemoglobin, platelet count, B-type natriuretic peptide (BNP), and N-terminal pro-B-type natriuretic peptide (NT-proBNP)]
- Baseline physical measures [including BMI, systolic and diastolic blood pressures-both the nearest to the index date in the highest in the 2-year lookback, and left ventricular ejection fraction (LVEF)]
- Concurrent medication use [angiotensin-converting enzyme inhibitors (ACEi), angiotensin receptor blockers (ARB), calcium channel blockers, beta-blockers, potassium-sparing diuretics, thiazide diuretics, loop diuretics, alpha-antagonists, vasodilators, anticoagulants, antiplatelet agents, statins, fibrates, bile acid sequestrants, proprotein convertase subtilisin/Kexin type 9 serine protease (PCSK9) inhibitors, ezetimibe, icosapent ethyl, and sacubitril/valsartan]
- Baseline healthcare utilization (number of hospitalizations, outpatient visits, and emergency department visits, and history of heart failure hospitalization)

Details of the coding strategy used to ascertain these variables is shown in **Supplementary Table E.** Descriptive statistics were presented using counts and percentages for categorical variables and medians with interquartile ranges for continuous variables. All analyses were pre-specified in a statistical analysis plan committed prior to any modeling. Deviations to the pre-specified statistical analysis plan are reported in the **Supplementary Material.**

#### Propensity Score Estimation and Overlap Weighting

To adjust for baseline confounding across the three treatment groups, propensity scores were estimated within each imputed dataset using multinomial logistic regression, with treatment group as the outcome and all covariates listed above as predictors.^11^ We then constructed overlap weights, which target the population of patients at clinical equipoise of receiving any of the three treatments. Covariate balance before and after weighting was evaluated using standardized mean differences (SMDs), with absolute SMD < 0.10 considered indicative of adequate balance.

#### Statistical Software

Analyses were performed using R version 4.4.1. Statistical code used in the analysis is made available in the **Code Supplement.**

## RESULTS

### Baseline Characteristics

### Anti-Diabetes Medication Cohort

**Figure 1** demonstrates how the study population was determined in the diabetes cohort. 265,917 patients were included in the primary analysis for the anti-diabetes medication cohort, of whom 91,227 (median age 65, 51% female) were prescribed GLP-1 RA, 124,663 (median age 71, 39% female) were prescribed SGLT2i, and 50,027 (median age 71, 48% female) were prescribed DPP-4i. Characteristics of the participants before overlap weighting are shown in **Table 1**.

**Figure 1.**
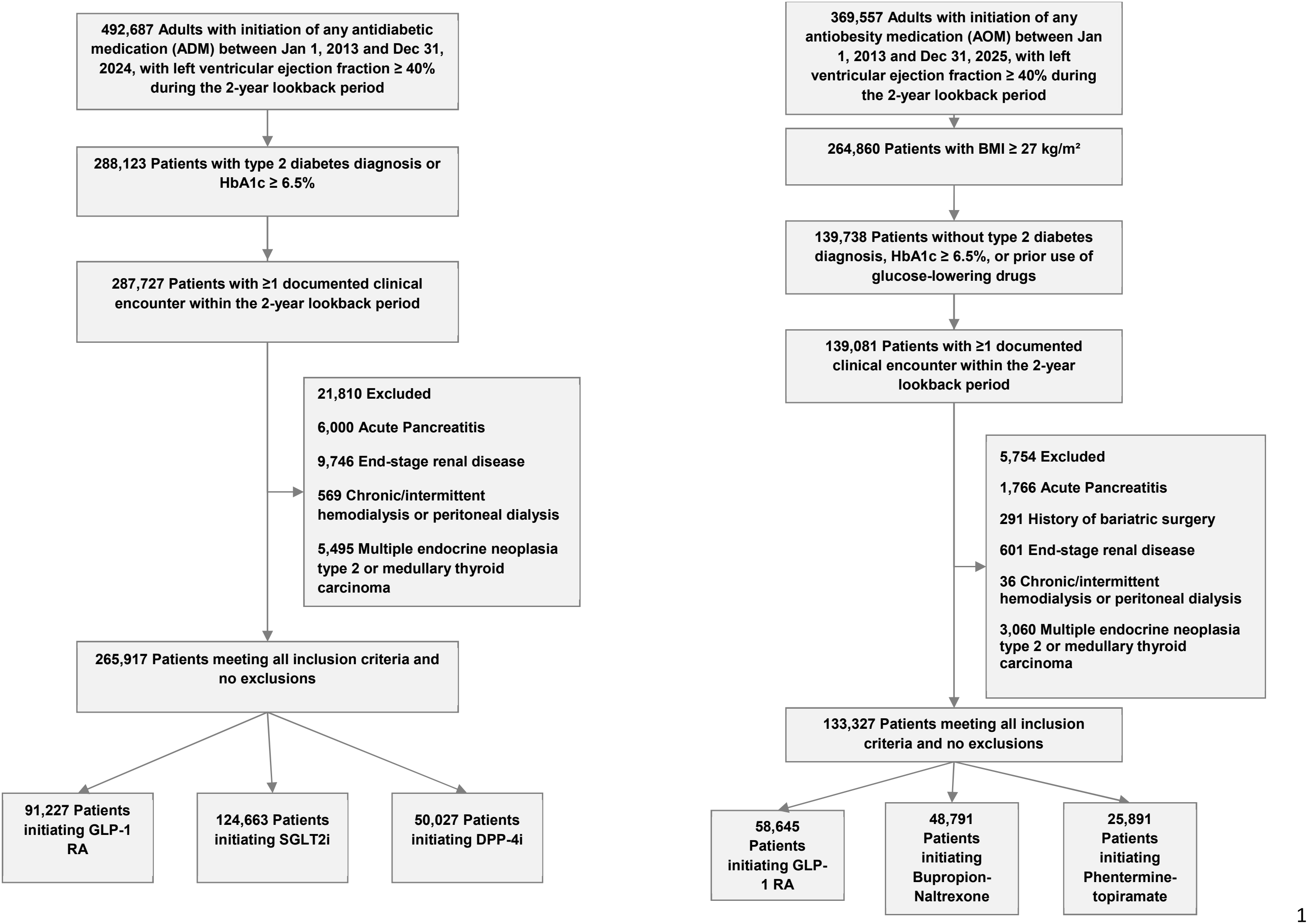
Study design diagram of patients with HFpEF allocated into treatment groups for both cohorts.

**Table 1.** Baseline descriptive characteristics of study participants.

| **Anti-Diabetes Medication Cohort** |  |  |  |  |  |  |  |
| **Characteristic** | **GLP-1 RA<br>(n=91,227)** | **SGLT2<br>(n=124,663)** | **DPP-4<br>(n=50,027)** | **SMD (GLP-1 vs SGLT2)** |  | **SMD (GLP-1 vs DPP-4)** |  |
|  |  |  |  | **Unweighted** | **OW-Weighted** | **Unweighted** | **OW-Weighted** |
|---|---|---|---|---|---|---|---|
| **Demographics** |  |  |  |  |  |  |  |
| Age, Median (Q1, Q3) | 65 (56, 73) | 71 (62, 79) | 71 (62, 79) | -0.51 | -0.07 | -0.51 | 0.05 |
| Sex, No. (%) |  |  |  |  |  |  |  |
| Female | 46760 (51) | 49113 (39) | 23810 (48) | 0.24 | -0.05 | 0.07 | -0.01 |
| Male | 44467 (49) | 75550 (61) | 26217 (52) | -0.24 | 0.05 | -0.07 | 0.01 |
| Race, No. (%) |  |  |  |  |  |  |  |
| White | 59001 (65) | 78077 (63) | 32084 (64) | 0.04 | 0.07 | 0.01 | -0.00 |
| Black | 14577 (16) | 18507 (15) | 8209 (16) | 0.03 | -0.01 | -0.01 | 0.02 |
| Asian | 2113 (2) | 5133 (4) | 2302 (5) | -0.10 | -0.01 | -0.13 | 0.03 |
| Other | 3140 (3) | 4963 (4) | 2181 (4) | -0.03 | -0.03 | -0.05 | -0.02 |
| American Indian or Alaska Native | 748 (1) | 827 (1) | 388 (1) | 0.02 | 0.00 | 0.01 | 0.02 |
| Native Hawaiian or Pacific Islander | 623 (1) | 882 (1) | 375 (1) | -0.00 | 0.04 | -0.01 | 0.03 |
| Unknown | 11025 (12) | 16274 (13) | 4488 (9) | -0.03 | -0.09 | 0.10 | -0.04 |
| Ethnicity, No. (%) |  |  |  |  |  |  |  |
| Not Hispanic/Latino | 71712 (79) | 96406 (77) | 41057 (82) | 0.03 | 0.03 | -0.09 | 0.01 |
| Hispanic/Latino | 7783 (9) | 10637 (9) | 4345 (9) | 0.00 | 0.02 | -0.01 | -0.01 |
| Unknown | 11732 (13) | 17620 (14) | 4625 (9) | -0.04 | -0.06 | 0.12 | -0.00 |
| **Healthcare Utilization** |  |  |  |  |  |  |  |
| History of Heart Failure Hospitalization, No. (%) | 4525 (5) | 12787 (10) | 3271 (7) | -0.20 | -0.01 | -0.07 | 0.01 |
| Number of hospitalization, Median (Q1, Q3) | 5 (2, 12) | 6 (2, 14) | 6 (2, 13) | -0.09 | -0.01 | -0.08 | -0.01 |
| Number of outpatient visits, Median (Q1, Q3) | 19 (7, 43) | 16 (5, 39) | 12 (3, 31) | 0.05 | 0.21 | -0.01 | -0.05 |
| Number of emergency department visits, Median (Q1, Q3) | 1 (0, 3) | 1 (0, 4) | 1 (0, 3) | -0.13 | -0.08 | 0.04 | 0.03 |
| **Laboratory Measures** |  |  |  |  |  |  |  |
| LVEF, Median (Q1, Q3) | 63 (58, 68) | 60 (52, 66) | 61 (55, 67) | 0.37 | -0.02 | 0.18 | -0.07 |
| HbA1c, Median (Q1, Q3) | 7.3 (6.5, 8.7) | 7.2 (6.4, 8.4) | 7.6 (6.7, 8.9) | 0.08 | 0.08 | -0.13 | 0.00 |
| HDL Cholesterol, Median (Q1, Q3) | 42 (35, 52) | 42 (34, 51) | 41 (34, 51) | 0.03 | -0.05 | 0.05 | -0.02 |
| LDL Cholesterol, Median (Q1, Q3) | 80 (60, 106) | 75 (55, 101) | 78 (58, 105) | 0.13 | 0.04 | 0.03 | 0.02 |
| Total Cholesterol, Median (Q1, Q3) | 155 (130, 186) | 147 (122, 178) | 153 (127, 185) | 0.17 | 0.04 | 0.05 | -0.00 |
| Serum Triglycerides, Median (Q1, Q3) | 141 (99, 202) | 128 (89, 186) | 138 (96, 201) | 0.11 | 0.06 | 0.02 | -0.03 |
| Serum Creatinine, Median (Q1, Q3) | 0.9 (0.8, 1.2) | 1.0 (0.8, 1.3) | 1.0 (0.8, 1.4) | -0.22 | -0.02 | -0.27 | -0.02 |
| AST, Median (Q1, Q3) | 21 (16, 28) | 21.0 (16.0-29.0) | 21 (16, 29) | -0.06 | 0.02 | -0.05 | 0.01 |
| ALT, Median (Q1, Q3) | 23 (16, 34) | 21.0 (15.0-32.0) | 21 (15, 32) | 0.02 | 0.02 | 0.01 | -0.01 |
| White Blood Cell Count, Median (Q1, Q3) | 7.7 (6.3, 9.5) | 7.7 (6.2, 9.6) | 7.9 (6.3, 10.0) | -0.02 | 0.06 | -0.11 | -0.00 |
| Hemoglobin, Median (Q1, Q3) | 13.3 (12.0, 14.4) | 12.8 (11.2-14.1) | 12.5 (10.8, 13.9) | 0.27 | 0.00 | 0.40 | -0.01 |
| Systolic Blood Pressure (nearest to index date), Median (Q1, Q3) | 136 (122, 152) | 135 (121, 151) | 135 (121, 151) | 0.06 | -0.00 | 0.06 | 0.03 |
| Systolic Blood Pressure (highest in lookback), Median (Q1, Q3) | 155 (138, 175) | 156 (138, 176) | 156 (131, 176) | -0.02 | -0.03 | -0.00 | 0.02 |
| Diastolic Blood Pressure (nearest to index date), Median (Q1, Q3) | 78 (69, 85) | 76 (67, 84) | 75 (67, 84) | 0.10 | 0.01 | 0.15 | 0.05 |
| Diastolic Blood Pressure (highest in lookback), Median (Q1, Q3) | 86 (78, 97) | 87 (78, 98) | 86 (77, 96) | -0.04 | -0.01 | 0.04 | 0.04 |
| BMI, Median (Q1, Q3) | 36.1 (31.3, 42.1) | 31.6 (27.3-37.0) | 31.1 (26.8-36.6) | 0.53 | 0.07 | 0.59 | 0.02 |
| NT-proBNP, Median (Q1, Q3) | 209 (67, 734) | 533 (136, 1880) | 434 (114, 1545) | -0.31 | -0.05 | -0.26 | -0.04 |
| BNP, Median (Q1, Q3) | 98 (34, 288) | 194 (59, 578) | 147 (47, 438) | -0.21 | -0.04 | -0.15 | -0.03 |
| **Comorbidities** |  |  |  |  |  |  |  |
| Cardiac Arrhythmias, No. (%) | 37433 (41) | 66552 (53) | 20791 (42) | -0.25 | -0.07 | -0.01 | -0.01 |
| Valvular Disease, No. (%) | 49075 (54) | 85374 (69) | 25993 (52) | -0.30 | -0.04 | 0.04 | 0.02 |
| Pulmonary Circulation Disorders, No. (%) | 8731 (10) | 18360 (15) | 4797 (10) | -0.16 | -0.02 | -0.00 | 0.01 |
| Peripheral Vascular Disorders, No. (%) | 56004 (61) | 87714 (70) | 29281 (59) | -0.19 | -0.06 | 0.06 | 0.01 |
| Hypertension, Uncomplicated, No. (%) | 71926 (79) | 96795 (78) | 35758 (72) | 0.03 | -0.07 | 0.17 | -0.03 |
| Hypertension, Complicated, No. (%) | 27526 (30) | 54477 (44) | 15222 (30) | -0.28 | -0.06 | -0.01 | -0.01 |
| Paralysis, No. (%) | 3900 (4) | 5969 (5) | 2815 (6) | -0.02 | -0.01 | -0.06 | -0.00 |
| Other Neurological Disorders, No. (%) | 68878 (76) | 97264 (78) | 35971 (72) | -0.06 | -0.06 | 0.08 | 0.01 |
| Chronic Pulmonary Disease, No. (%) | 27407 (30) | 36773 (30) | 13297 (27) | 0.01 | -0.03 | 0.08 | -0.00 |
| Hypothyroidism, No. (%) | 14587 (16) | 18801 (15) | 7118 (14) | 0.03 | -0.03 | 0.05 | -0.02 |
| Renal Failure, No. (%) | 26085 (29) | 52161 (42) | 18723 (37) | -0.28 | -0.04 | -0.19 | -0.01 |
| Liver Disease, No. (%) | 9827 (11) | 9779 (8) | 3276 (7) | 0.10 | -0.02 | 0.15 | -0.03 |
| Peptic Ulcer Disease excluding bleeding, No. (%) | 1483 (2) | 2621 (2) | 965 (2) | -0.04 | -0.01 | -0.02 | -0.00 |
| AIDS/HIV, No. (%) | 359 (0) | 381 (0) | 137 (0) | 0.01 | 0.08 | 0.02 | 0.09 |
| Lymphoma, No. (%) | 812 (1) | 1703 (1) | 637 (1) | -0.05 | 0.00 | -0.04 | -0.01 |
| Metastatic Cancer, No. (%) | 1026 (1) | 2050 (2) | 895 (2) | -0.04 | -0.04 | -0.06 | -0.06 |
| Solid Tumor without Metastasis, No. (%) | 14215 (16) | 19791 (16) | 7408 (15) | -0.01 | -0.03 | 0.02 | -0.03 |
| Rheumatoid Arthritis/Collagen Vascular Diseases, No. (%) | 6500 (7) | 7480 (6) | 2696 (5) | 0.05 | -0.03 | 0.07 | -0.02 |
| Coagulopathy, No. (%) | 7269 (8) | 14452 (12) | 4311 (9) | -0.12 | -0.03 | -0.02 | 0.00 |
| Obesity, No. (%) | 56904 (62) | 53242 (43) | 16410 (33) | 0.40 | -0.07 | 0.62 | -0.06 |
| Weight Loss, No. (%) | 2461 (3) | 7126 (6) | 2993 (6) | -0.15 | 0.02 | -0.16 | 0.04 |
| Fluid and Electrolyte Disorders, No. (%) | 84533 (93) | 113894 (91) | 43639 (87) | 0.05 | -0.10 | 0.18 | -0.02 |
| Blood Loss Anemia, No. (%) | 2468 (3) | 4371 (4) | 1446 (3) | -0.05 | -0.00 | -0.01 | 0.01 |
| Deficiency Anemia, No. (%) | 8850 (10) | 15558 (13) | 5061 (10) | -0.09 | -0.03 | -0.01 | -0.02 |
| Alcohol Abuse, No. (%) | 19135 (21) | 28940 (23) | 6937 (14) | -0.05 | -0.07 | 0.19 | -0.05 |
| Drug Abuse, No. (%) | 31667 (35) | 46729 (38) | 14028 (28) | -0.06 | -0.05 | 0.14 | -0.03 |
| Psychoses, No. (%) | 871 (1) | 1253 (1) | 632 (1) | -0.01 | -0.02 | -0.03 | -0.00 |
| Depression, No. (%) | 18376 (20) | 19651 (16) | 7429 (15) | 0.11 | -0.02 | 0.14 | -0.02 |
| Diabetes, Uncomplicated, No. (%) | 70836 (78) | 89254 (72) | 35301 (71) | 0.14 | -0.06 | 0.16 | -0.01 |
| Diabetes, Complicated, No. (%) | 80058 (88) | 106004 (85) | 41144 (82) | 0.08 | -0.09 | 0.15 | -0.03 |
| Congestive Heart Failure, No. (%) | 17624 (19) | 54424 (44) | 11275 (23) | -0.54 | -0.00 | -0.08 | 0.04 |
| **Medication Exposures** |  |  |  |  |  |  |  |
| ACE inhibitor, No. (%) | 30974 (34) | 45737 (37) | 18387 (37) | -0.06 | 0.03 | -0.06 | 0.02 |
| ARB, No. (%) | 32735 (36) | 53670 (43) | 14568 (29) | -0.15 | -0.06 | 0.14 | 0.00 |
| Calcium channel blocker, No. (%) | 39731 (44) | 65749 (53) | 23027 (46) | -0.18 | -0.00 | -0.05 | 0.01 |
| Beta blocker, No. (%) | 57198 (63) | 94943 (76) | 32509 (65) | -0.30 | -0.02 | -0.05 | -0.00 |
| Potassium-sparing diuretic, No. (%) | 11072 (12) | 25999 (21) | 5436 (11) | -0.24 | -0.02 | 0.04 | 0.00 |
| Thiazide diuretic, No. (%) | 27305 (30) | 33440 (27) | 12550 (25) | 0.07 | -0.04 | 0.11 | 0.00 |
| Loop diuretic, No. (%) | 29961 (33) | 66775 (54) | 19644 (39) | -0.43 | -0.02 | -0.13 | 0.01 |
| Alpha antagonists, No. (%) | 2379 (3) | 4004 (3) | 1519 (3) | -0.04 | -0.01 | -0.03 | -0.00 |
| Vasodilator, No. (%) | 22669 (25) | 42152 (34) | 15277 (31) | -0.20 | -0.02 | -0.13 | -0.01 |
| Anticoagulant, No. (%) | 19304 (21) | 39312 (32) | 11100 (22) | -0.24 | -0.02 | -0.02 | 0.00 |
| Antiplatelet, No. (%) | 58375 (64) | 91444 (73) | 33764 (68) | -0.20 | -0.04 | -0.07 | -0.02 |
| Statin, No. (%) | 65021 (71) | 97785 (78) | 34506 (69) | -0.17 | -0.05 | 0.05 | -0.03 |
| Fibrate, No. (%) | 4384 (5) | 5353 (4) | 2389 (5) | 0.02 | -0.00 | 0.00 | -0.02 |
| Bile acid sequestrant, No. (%) | 1059 (1) | 1510 (1) | 646 (1) | -0.00 | -0.01 | -0.01 | -0.02 |
| PCSK9 inhibitor, No. (%) | 1766 (2) | 1935 (2) | 326 (1) | 0.03 | -0.02 | 0.11 | -0.07 |
| Ezetimibe, No. (%) | 5801 (6) | 8512 (7) | 1872 (4) | -0.02 | 0.01 | 0.12 | 0.04 |
| Icosapent ethyl, No. (%) | 1160 (1) | 160 (1) | 630 (1) | 0.00 | -0.01 | 0.00 | -0.02 |
| Sacubitril/valsartan, No. (%) | 5971 (7) | 16885 (14) | 2824 (6) | -0.23 | -0.02 | 0.04 | 0.02 |
| **Anti-Obesity Medication Cohort** |  |  |  |  |  |  |  |
| **Characteristic** | **GLP-1 RA<br>(n=58,645)** | **NB<br>(n=48,791)** | **PT<br>(n=25,891)** | **SMD (GLP-1 vs NB)** |  | **SMD (GLP-1 vs PT)** |  |
|  |  |  |  | **Unweighted** | **OW-Weighted** | **Unweighted** | **OW-Weighted** |
| **Demographics** |  |  |  |  |  |  |  |
| Age, Median (Q1, Q3) | 60 (50, 69) | 59 (46, 69) | 53 (41, 64) | 0.10 | -0.01 | 0.41 | -0.06 |
| Sex, No. (%) |  |  |  |  |  |  |  |
| Female | 36340 (62) | 28917 (59) | 19578 (76) | 0.06 | 0.02 | -0.30 | 0.07 |
| Male | 22305 (38) | 19874 (41) | 6313 (24) | -0.06 | -0.02 | 0.30 | -0.07 |
| Race, No. (%) |  |  |  |  |  |  |  |
| White | 40482 (69) | 36970 (76) | 17465 (68) | -0.15 | -0.01 | 0.03 | 0.05 |
| Black | 6854 (12) | 4393 (9) | 4355 (17) | 0.09 | 0.03 | -0.15 | -0.01 |
| Asian | 823 (1) | 434 (1) | 263 (1) | 0.05 | -0.02 | 0.04 | -0.11 |
| Other | 1359 (2) | 1144 (2) | 789 (3) | -0.00 | 0.01 | -0.05 | 0.03 |
| American Indian or Alaska Native | 325 (1) | 340 (1) | 178 (1) | -0.02 | -0.01 | -0.02 | -0.01 |
| Native Hawaiian or Pacific Islander | 200 (0) | 131 (0) | 94 (0) | 0.01 | -0.07 | -0.00 | -0.08 |
| Unknown | 8602 (15) | 5379 (11) | 2747 (11) | 0.11 | -0.01 | 0.12 | -0.02 |
| Ethnicity, No. (%) |  |  |  |  |  |  |  |
| Not Hispanic/Latino | 45550 (78) | 40427 (83) | 20784 (80) | -0.13 | -0.00 | -0.06 | -0.00 |
| Hispanic/Latino | 4167 (7) | 2618 (5) | 2245 (9) | 0.07 | 0.02 | -0.06 | 0.01 |
| Unknown | 8928 (15) | 5746 (12) | 2862 (11) | 0.10 | -0.01 | 0.12 | -0.01 |
| **Healthcare Utilization** |  |  |  |  |  |  |  |
| History of Heart Failure Hospitalization, No. (%) | 1291 (2) | 1307 (3) | 471 (2) | -0.03 | -0.01 | 0.03 | 0.00 |
| Number of hospitalization, Median (Q1, Q3) | 4 (1, 8) | 5 (2, 11) | 5 (2, 11) | -0.24 | 0.05 | -0.25 | 0.03 |
| Number of outpatient visits, Median (Q1, Q3) | 17 (8, 38) | 17 (7, 40) | 17 (7, 37) | -0.01 | 0.04 | 0.03 | 0.01 |
| Number of emergency department visits, Median (Q1, Q3) | 0 (0, 2) | 1 (0, 3) | 1 (0, 4) | -0.31 | 0.07 | -0.34 | 0.04 |
| **Laboratory Measures** |  |  |  |  |  |  |  |
| LVEF, Median (Q1, Q3) | 64 (60, 69) | 63 (58, 68) | 63 (60, 68) | 0.14 | 0.01 | 0.08 | 0.01 |
| HbA1c, Median (Q1, Q3) | 5.6 (5.3-5.9) | 5.5 (5.2, 5.8) | 5.5 (5.2, 5.8) | 0.21 | -0.01 | 0.23 | -0.02 |
| HDL Cholesterol, Median (Q1, Q3) | 49.0 (41.0-60.0) | 49 (40, 61) | 50 (41, 60) | -0.00 | 0.02 | -0.01 | 0.01 |
| LDL Cholesterol, Median (Q1, Q3) | 97 (74, 122) | 98 (75, 124) | 101 (79, 126) | -0.04 | 0.02 | -0.12 | 0.01 |
| Total Cholesterol, Median (Q1, Q3) | 174 (148, 202) | 177 (150, 205) | 179 (153, 206) | -0.06 | 0.03 | -0.11 | 0.02 |
| Serum Triglycerides, Median (Q1, Q3) | 114 (83, 160) | 115 (82, 163) | 110 (79, 158) | -0.04 | 0.01 | 0.02 | 0.01 |
| Serum Creatinine, Median (Q1, Q3) | 0.9 (0.7, 1.0) | 0.8 (0.7, 1.0) | 0.8 (0.7, 1.0) | -0.02 | -0.01 | 0.12 | -0.02 |
| AST, Median (Q1, Q3) | 21 (17, 26) | 21 (17, 28) | 20 (16, 26) | -0.13 | 0.01 | 0.00 | 0.02 |
| ALT, Median (Q1, Q3) | 23 (17, 33) | 22 (16, 33) | 21 (15, 30) | -0.03 | 0.01 | 0.06 | 0.00 |
| White Blood Cell Count, Median (Q1, Q3) | 7.0 (5.8, 8.6) | 7.4 (5.9, 9.2) | 7.2 (5.9, 9.0) | -0.15 | 0.01 | -0.10 | 0.02 |
| Hemoglobin, Median (Q1, Q3) | 13.8 (13, 15) | 13.6 (12.4, 14.7) | 13.3 (12.3, 14.3) | 0.16 | -0.01 | 0.28 | -0.01 |
| Systolic Blood Pressure (nearest to index date), Median (Q1, Q3) | 132 (121, 148) | 130 (120, 145) | 130 (120, 144) | 0.12 | -0.02 | 0.14 | -0.02 |
| Systolic Blood Pressure (highest in lookback), Median (Q1, Q3) | 149 (134, 168) | 147.0 (132, 166) | 146 (132, 165) | 0.08 | -0.01 | 0.11 | -0.03 |
| Diastolic Blood Pressure (nearest to index date), Median (Q1, Q3) | 80 (72, 86) | 79.0 (71, 85) | 80 (72, 86) | 0.08 | 0.01 | 0.05 | -0.00 |
| Diastolic Blood Pressure (highest in lookback), Median (Q1, Q3) | 88 (80, 96) | 87.0 (80.0-96.0) | 88 (80, 96) | 0.02 | -0.01 | 0.00 | 0.01 |
| BMI, Median (Q1, Q3) | 36.8 (32.5, 42.6) | 32.1 (28.6, 37.1) | 34.4 (30.1, 40.4) | 0.58 | -0.03 | 0.26 | 0.03 |
| NT-proBNP, Median (Q1, Q3) | 82 (36, 211) | 97 (38, 272) | 82 (36, 215) | -0.11 | -0.03 | -0.02 | -0.05 |
| BNP, Median (Q1, Q3) | 41 (19, 102) | 47 (20, 129) | 41 (19, 106) | -0.08 | -0.03 | -0.02 | -0.04 |
| **Comorbidities** |  |  |  |  |  |  |  |
| Cardiac Arrhythmias, No. (%) | 24187 (41) | 18891 (39) | 8482 (33) | 0.05 | -0.02 | 0.18 | -0.03 |
| Valvular Disease, No. (%) | 28463 (49 | 20658 (42) | 8451 (33) | 0.12 | -0.00 | 0.33 | -0.01 |
| Pulmonary Circulation Disorders, No. (%) | 4436 (8 | 3868 (8) | 1724 (7) | -0.01 | 0.00 | 0.04 | 0.02 |
| Peripheral Vascular Disorders, No. (%) | 32241 (55) | 24856 (51) | 13735 (53) | 0.08 | -0.00 | 0.04 | 0.04 |
| Hypertension, Uncomplicated, No. (%) | 40014 (68) | 28801 (59) | 13714 (53) | 0.19 | 0.00 | 0.32 | -0.05 |
| Hypertension, Complicated, No. (%) | 7253 (12) | 5833 (12) | 2181 (8) | 0.01 | -0.00 | 0.13 | -0.02 |
| Paralysis, No. (%) | 1129 (2 | 1760 (4) | 1412 (6) | -0.10 | 0.02 | -0.19 | 0.04 |
| Other Neurological Disorders, No. (%) | 38481 (66) | 32172 (66) | 18209 (70) | -0.01 | 0.00 | -0.10 | 0.04 |
| Chronic Pulmonary Disease, No. (%) | 15010 (26) | 15259 (31) | 7568 (29) | -0.13 | 0.01 | -0.08 | 0.02 |
| Hypothyroidism, No. (%) | 9248 (16) | 7032 (14) | 3824 (15) | 0.04 | 0.01 | 0.03 | -0.00 |
| Renal Failure, No. (%) | 5908 (10) | 6083 (13) | 2241 (9) | -0.08 | -0.00 | 0.05 | -0.03 |
| Liver Disease, No. (%) | 5044 (9) | 4292 (9) | 1594 (6) | -0.01 | -0.00 | 0.09 | -0.04 |
| Peptic Ulcer Disease excluding bleeding, No. (%) | 655 (1) | 826 (2) | 418 (2) | -0.05 | -0.01 | -0.04 | -0.01 |
| AIDS/HIV, No. (%) | 184 (0) | 230 (1) | 84 (0) | -0.03 | -0.02 | -0.00 | -0.12 |
| Lymphoma, No. (%) | 406 (1) | 530 (1) | 184 (1) | -0.04 | 0.05 | -0.00 | 0.05 |
| Metastatic Cancer, No. (%) | 460 (1) | 687 (1) | 252 (1) | -0.06 | 0.02 | -0.02 | -0.02 |
| Solid Tumor without Metastasis, No. (%) | 9229 (16) | 7403 (15) | 3419 (13) | 0.02 | 0.03 | 0.07 | -0.02 |
| Rheumatoid Arthritis/Collagen Vascular Diseases, No. (%) | 4556 (8) | 3949 (8) | 2400 (9) | -0.01 | -0.01 | -0.05 | 0.02 |
| Coagulopathy, No. (%) | 3320 (6) | 3553 (7) | 1390 (5) | -0.07 | 0.01 | 0.01 | 0.00 |
| Obesity, No. (%) | 45110 (77) | 19973 (41) | 14282 (55) | 0.79 | 0.02 | 0.47 | 0.02 |
| Weight Loss, No. (%) | 737 (1) | 1892 (4) | 711 (3) | -0.17 | -0.11 | 0.04 | 0.05 |
| Fluid and Electrolyte Disorders, No. (%) | 44001 (75) | 32637 (67) | 15524 (60) | 0.18 | 0.00 | 0.33 | -0.04 |
| Blood Loss Anemia, No. (%) | 1216 (2) | 1080 (2) | 659 (3) | -0.01 | 0.01 | -0.03 | 0.00 |
| Deficiency Anemia, No. (%) | 4358 (7) | 4027 (8) | 2330 (9) | -0.03 | 0.02 | -0.06 | 0.02 |
| Alcohol Abuse, No. (%) | 12069 (21) | 11808 (24) | 3778 (15) | -0.09 | 0.01 | 0.16 | -0.06 |
| Drug Abuse, No. (%) | 17352 (30) | 22376 (46) | 7746 (30) | -0.34 | 0.02 | -0.01 | -0.02 |
| Psychoses, No. (%) | 219 (0) | 864 (2) | 367 (1) | -0.14 | 0.05 | -0.11 | 0.06 |
| Depression, No. (%) | 11157 (19) | 22083 (45) | 6842 (26) | -0.59 | 0.01 | -0.18 | 0.05 |
| Diabetes, Uncomplicated, No. (%) | 275 (1) | 155 (0) | 90 (0) | 0.02 | -0.02 | 0.02 | -0.02 |
| Diabetes, Complicated, No. (%) | 330 (1) | 194 (0) | 102 (0) | 0.02 | -0.01 | 0.02 | -0.01 |
| Congestive Heart Failure, No. (%) | 5773 (10) | 5085 (10) | 1656 (6) | -0.02 | -0.01 | 0.13 | -0.02 |
| **Medication Exposures** |  |  |  |  |  |  |  |
| ACE inhibitor, No. (%) | 11340 (19) | 10695 (22) | 4526 (18) | -0.06 | 0.02 | 0.05 | -0.02 |
| ARB, No. (%) | 19052 (33) | 10501 (22) | 4764 (18) | 0.25 | -0.00 | 0.33 | -0.04 |
| Calcium channel blocker, No. (%) | 19996 (34) | 15515 (32) | 6981 (27) | 0.05 | -0.02 | 0.16 | -0.03 |
| Beta blocker, No. (%) | 30656 (52) | 24902 (51) | 11865 (46) | 0.02 | -0.01 | 0.13 | -0.03 |
| Potassium-sparing diuretic, No. (%) | 5747 (10) | 3867 (8) | 1913 (7) | 0.07 | 0.03 | 0.09 | 0.01 |
| Thiazide diuretic, No. (%) | 15661 (27) | 9839 (20) | 5314 (21) | 0.15 | 0.01 | 0.15 | -0.01 |
| Loop diuretic, No. (%) | 10558 (18) | 9703 (20) | 4275 (17) | -0.05 | -0.00 | 0.04 | -0.01 |
| Alpha antagonists, No. (%) | 974 (2) | 1188 (2) | 579 (2) | -0.05 | 0.01 | -0.04 | 0.02 |
| Vasodilator, No. (%) | 8787 (15) | 8020 (16) | 3954 (15) | -0.04 | 0.03 | -0.01 | -0.00 |
| Anticoagulant, No. (%) | 10463 (18) | 7785 (16) | 3078 (12) | 0.05 | -0.02 | 0.17 | 0.00 |
| Antiplatelet, No. (%) | 28230 (48) | 24096 (49) | 11898 (46) | -0.03 | -0.01 | 0.04 | -0.02 |
| Statin, No. (%) | 29351 (50) | 21884 (45) | 10202 (39) | 0.10 | -0.03 | 0.22 | -0.05 |
| Fibrate, No. (%) | 1118 (2) | 884 (2) | 387 (2) | 0.01 | -0.02 | 0.03 | -0.04 |
| Bile acid sequestrant, No. (%) | 578 (1) | 615 (1) | 322 (1) | -0.03 | 0.02 | -0.02 | 0.03 |
| PCSK9 inhibitor, No. (%) | 1495 (3) | 496 (1) | 171 (1) | 0.12 | 0.02 | 0.15 | 0.15 |
| Ezetimibe, No. (%) | 3737 (6) | 1635 (3) | 630 (2) | 0.14 | -0.00 | 0.19 | -0.02 |
| Icosapent ethyl, No. (%) | 533 (1) | 325 (1) | 181 (1) | 0.03 | -0.01 | 0.02 | -0.00 |
| Sacubitril/valsartan, No. (%) | 3776 (6) | 1952 (4) | 813 (3) | 0.11 | -0.01 | 0.15 | -0.02 |

In the GLP-1 RA versus SGLT2i comparison, patients receiving GLP-1 RA prescriptions had higher median BMI (36.1 vs. 31.6 kg/m^2^). Additionally, a higher percent of patients prescribed SGLT2i were also prescribed ACEi, ARB, beta blockers, calcium-channel blockers, potassium-sparing diuretics, loop diuretics, and angiotensin receptor/nephrilysin inhibitor (ARNI) than patient’s prescribed GLP-1 RAs. In the GLP-1 RA versus DPP-4i comparison, patients receiving GLP-1 RA prescriptions had higher median BMI (36.1 vs. 31.1 kg/m^2^). Patients prescribed DPP-4i and GLP-1 RA had similar concurrent medication prescriptions of ARBs, beta blockers, potassium-sparing diuretics, and thiazide diuretics.

### Anti-Obesity Medication Cohort

Determination of the study population for each analysis is shown in **Figure 1**. 133,327 patients were included in the primary analysis for the anti-obesity medication cohort, of whom 58,645 (median age 60, 62% female) were prescribed a GLP-1 RA, 48,791 (median age 59, 59% female) were prescribed NB, and 25,891 (median age 53, 76% female) were prescribed PT. Baseline characteristics of the participants before overlap weighting are shown in **Table 1**.

In the GLP-1 RA versus NB comparison, patients prescribed a GLP-1 RA had a higher median BMI (36.8 vs. 32.1 kg/m^2^). Those prescribed NB were more likely to be concurrently prescribed potassium-sparing diuretics than those who were prescribed GLP-1 RA. In the GLP-1 RA versus PT comparison, patients receiving GLP-1 RA prescriptions had higher median BMIs (36.8 vs. 34.4 kg/m^2^). Those receiving PT prescriptions had increased concurrent use of potassium-sparing diuretics and PCSK9 inhibitors.

### Primary End Point

### Anti-Diabetes Medication Cohort

Crude and adjusted hazard ratios for primary end point (time to first occurrence of a composite HF endpoint consisting of: HF hospitalization, urgent HF visit, or CV death at one year) are shown in **Table 2**. Unadjusted and overlap-weighted cumulative incidence curves for the primary end point are shown in **Supplementary Figure A**. As demonstrated in **Figure 2**, after overlap weighting (ow), GLP-1 RAs were associated with lower rates of the primary endpoint compared with both SGLT2i (owHR 0.73 [95% CI 0.69-0.78]) and DPP-4i (owHR 0.83 [95% CI 0.78-0.88]). DPP-4i prescription was associated with lower rates of the primary endpoint compared to SGLT2i (owHR 0.89 [95% CI 0.84-0.94]).

**Figure 2.**
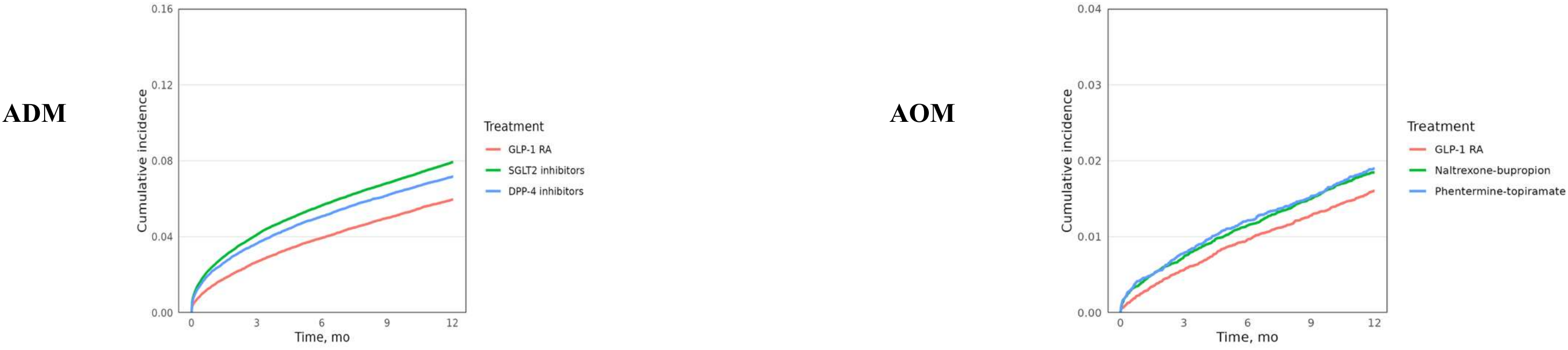
Overlap-weighted cumulative incidence curves for the primary clinical endpoint.

**Table 2.** Crude and adjusted hazard ratios and E-values for primary, secondary, and falsification endpoints in the ADM and AOM cohorts.

| **Anti-Diabetes Medication Cohort** |  |  |  |  |  |  |  |  |  |
| **Outcome** | **GLP-1 RA vs SGLT2 (Ref: SGLT2)** |  | **E-value (95% CI)** | **GLP-1 RA vs DPP-4 (Ref: DPP-4)** |  | **E-value (95% CI)** | **DPP-4 vs SGLT2 (Ref: SGLT2)** |  | **E-value (95% CI)** |
|  | **Crude** | **Adjusted** |  | **Crude** | **Adjusted** |  | **Crude** | **Adjusted** |  |
|---|---|---|---|---|---|---|---|---|---|
| Primary endpoint |  |  |  |  |  |  |  |  |  |
| Composite HF Endpoint | 0.41 (0.40-0.43) | 0.73 (0.69-0.78) | 2.08 (1.88) | 0.59 (0.56-0.62) | 0.83 (0.78-0.88) | 1.70 (1.53) | 0.70 (0.67-0.72) | 0.89 (0.84-0.94) | 1.50 (1.32) |
| Secondary endpoints |  |  |  |  |  |  |  |  |  |
| All-cause mortality | 0.34 (0.32-0.35) | 0.76 (0.70-0.83) | 1.96 (1.70) | 0.28 (0.27-0.29) | 0.64 (0.59-0.70) | 2.50 (2.21) | 1.21 (1.17-1.26) | 1.18 (1.10-1.26) | 1.64 (1.43) |
| Expanded composite CV endpoint | 0.70 (0.67-0.74) | 0.91 (0.86-0.97) | 1.43 (1.21) | 0.60 (0.57-0.63) | 0.85 (0.80-0.91) | 1.63 (1.43) | 1.18 (1.13-1.23) | 1.07 (1.00-1.14) | 1.34 (1.00) |
| Non-fatal stroke | 0.74 (0.70-0.78) | 0.92 (0.86-0.98) | 1.39 (1.16) | 0.53 (0.50-0.57) | 0.79 (0.73-0.85) | 1.85 (1.63) | 1.38 (1.31-1.46) | 1.16 (1.08-1.25) | 1.59 (1.37) |
| Coronary revascularization | 0.52 (0.47-0.58) | 0.80 (0.69-0.92) | 1.81 (1.39) | 0.79 (0.69-0.90) | 1.08 (0.92-1.26) | 1.37 (1.00) | 0.66 (0.59-0.74) | 0.73 (0.64-0.85) | 2.08 (1.63) |
| HF hospitalization or urgent HF visit | 0.41 (0.40-0.43) | 0.73 (0.68-0.78) | 2.08 (1.88) | 0.60 (0.58-0.63) | 0.83 (0.78-0.88) | 1.70 (1.53) | 0.68 (0.66-0.71) | 0.88 (0.83-0.93) | 1.53 (1.36) |
| HbA1c ≥ 6.5% | 0.98 (0.94-1.02) | 1.01 (0.95-1.08) | 1.11 (1.00) | 0.59 (0.56-0.62) | 0.70 (0.64-0.76) | 2.21 (1.96) | 1.66 (1.59-1.73) | 1.45 (1.34-1.57) | 2.26 (2.02) |
| Composite nephropathy | 0.54 (0.53-0.56) | 0.84 (0.76-0.92) | 1.67 (1.39) | 0.53 (0.52-0.55) | 0.88 (0.78-0.99) | 1.53 (1.11) | 1.02 (0.99-1.05) | 0.95 (0.90-1.00) | 1.29 (1.00) |
| HbA1c ≥ 5.7% | 0.88 (0.74-1.05) | 0.89 (0.66-1.19) | 1.50 (1.00) | 0.49 (0.39-0.62) | 0.60 (0.43-0.83) | 2.72 (1.70) | 1.79 (1.46-2.19) | 1.48 (1.12-1.96) | 2.32 (1.49) |
| Falsification endpoint |  |  |  |  |  |  |  |  |  |
| Abdominal hernia | 0.91 (0.85-0.98) | 0.93 (0.86-1.02) | 1.36 (1.00) | 1.01 (0.92-1.10) | 0.95 (0.85-1.06) | 1.29 (1.00) | 0.91 (0.83-0.99) | 0.98 (0.89-1.09) | 1.16 (1.00) |
| **Anti-Obesity Medication Cohort** |  |  |  |  |  |  |  |  |  |
| **Outcome** | **GLP-1 RA vs NB (Ref: NB)** |  | **E-value (95% CI)** | **GLP-1 RA vs PT (Ref: PT)** |  | **E-value (95% CI)** | **PT vs NB (Ref: NB)** |  | **E-value (95% CI)** |
|  | **Crude** | **Adjusted** |  | **Crude** | **Adjusted** |  | **Crude** | **Adjusted** |  |
| Primary endpoint |  |  |  |  |  |  |  |  |  |
| Composite HF Endpoint | 0.72 (0.67-0.79) | 0.81 (0.71-0.94) | 1.77 (1.32) | 1.19 (1.06-1.33) | 0.90 (0.75-1.06) | 1.46 (1.00) | 0.61 (0.55-0.68) | 0.91 (0.73-1.14) | 1.43 (1.00) |
| Secondary endpoints |  |  |  |  |  |  |  |  |  |
| All-cause mortality | 0.18 (0.16-0.20) | 0.31 (0.25-0.38) | 5.91 (4.70) | 0.39 (0.33-0.45) | 0.40 (0.32-0.50) | 4.44 (3.41) | 0.46 (0.41-0.51) | 0.77 (0.65-0.92) | 1.92 (1.39) |
| Expanded composite CV endpoint | 0.51 (0.46-0.56) | 0.69 (0.60-0.80) | 2.26 (1.81) | 0.48 (0.43-0.53) | 0.66 (0.56-0.77) | 2.40 (1.92) | 1.06 (0.97-1.16) | 1.05 (0.93-1.19) | 1.28 (1.00) |
| Non-fatal stroke | 0.40 (0.36-0.45) | 0.61 (0.52-0.73) | 2.66 (2.08) | 0.32 (0.28-0.36) | 0.52 (0.44-0.62) | 3.26 (2.61) | 1.25 (1.13-1.38) | 1.17 (1.02-1.35) | 1.62 (1.16) |
| Coronary revascularization | 0.67 (0.53-0.86) | 0.79 (0.57-1.10) | 1.85 (1.00) | 1.34 (0.93-1.94) | 1.08 (0.70-1.64) | 1.37 (1.00) | 0.50 (0.35-0.72) | 0.74 (0.49-1.11) | 2.04 (1.00) |
| HF hospitalization or urgent HF visit | 0.73 (0.68-0.80) | 0.82 (0.71-0.94) | 1.74 (1.32) | 1.19 (1.06-1.33) | 0.89 (0.75-1.06) | 1.50 (1.00) | 0.62 (0.55-0.69) | 0.91 (0.73-1.14) | 1.43 (1.00) |
| HbA1c ≥6.5% | 1.09 (0.98-1.21) | 0.90 (0.78-1.03) | 1.46 (1.00) | 1.35 (1.18-1.55) | 1.11 (0.94-1.31) | 1.46 (1.00) | 0.81 (0.70-0.93) | 0.81 (0.68-0.96) | 1.77 (1.25) |
| Composite nephropathy | 0.50 (0.46-0.54) | 0.62 (0.55-0.71) | 2.61 (2.17) | 0.67 (0.61-0.74) | 0.73 (0.65-0.83) | 2.08 (1.70) | 0.74 (0.68-0.81) | 0.85 (0.75-0.98) | 1.63 (1.16) |
| HbA1c ≥ 5.7% | 1.02 (0.91-1.14) | 0.91 (0.78-1.05) | 1.43 (1.00) | 1.17 (1.02-1.34) | 1.04 (0.88-1.22) | 1.24 (1.00) | 0.87 (0.76-1.01) | 0.87 (0.74-1.03) | 1.56 (1.00) |
| Falsification endpoint |  |  |  |  |  |  |  |  |  |
| Abdominal hernia | 1.05 (0.94-1.18) | 1.06 (0.91-1.23) | 1.31 (1.00) | 1.20 (1.05-1.38) | 1.00 (0.84-1.18) | 1.00 (1.00) | 0.88 (0.76-1.01) | 1.06 (0.90-1.26) | 1.31 (1.00) |

### Anti-Obesity Medication Cohort

Crude and adjusted hazard ratios of the primary end point (time to first occurrence of a composite HF endpoint consisting of: HF hospitalization, urgent HF visit, or CV death at one year) are shown in **Table 2**. Unadjusted and overlap-weighted cumulative incidence curves for the primary end point are shown in **Supplementary Figure B**. As shown in **Figure 2**, after overlap weighting, GLP-1 RA was associated with lower hazards of the primary endpoint compared to NB (owHR 0.81 [95% CI 0.71-0.94]). There were no significant decreases in rates of the primary endpoint in patients prescribed GLP-1 RA compared with PT (owHR 0.90 [95% CI 0.75-1.06]) or in patients prescribed PT compared with NB (owHR 0.91 [95% CI 0.73-1.14]).

### Secondary Clinical End Points Anti-Diabetes Medication Cohort

**Table 2** shows crude and adjusted event hazard ratios for the secondary clinical end points in the anti-diabetes medication cohort. **Figure 3** shows a Forest plot of the overlap-weighted clinical endpoints. As summarized in **Table 2** and **Figure 3**, both SGLT2i and DPP-4 were associated with higher risks of all-cause death, expanded composite CV endpoint, non-fatal stroke, HF hospitalization or urgent HF visit, and composite nephropathy endpoint in comparison to the GLP-1 RA. DPP-4 was additionally associated with higher risks of HbA1c ≥ 48 mmol/mol (6.5%) and HbA1c ≥ 39 mmol/mol (5.7%) compared with GLP-1 RA. Compared with SGLT2i, DPP-4i was associated with higher risks of all-cause death, non-fatal stroke, HbA1c ≥ 48 mmol/mol (6.5%), and HbA1c ≥ 39 mmol/mol (5.7%), and lower risks of coronary revascularization and HF hospitalization or urgent HF visit. **Supplementary Table D** demonstrates the proportion of patients achieving a HbA1c reduction is less than 39 mmol/mol (5.7%). At six and twelve months, GLP-1 RA prescriptions are associated with greater proportions of patients with a HbA1c less than 5.7% than those receiving SGLT2i and DPP-4i prescriptions.

**Figure 3.**
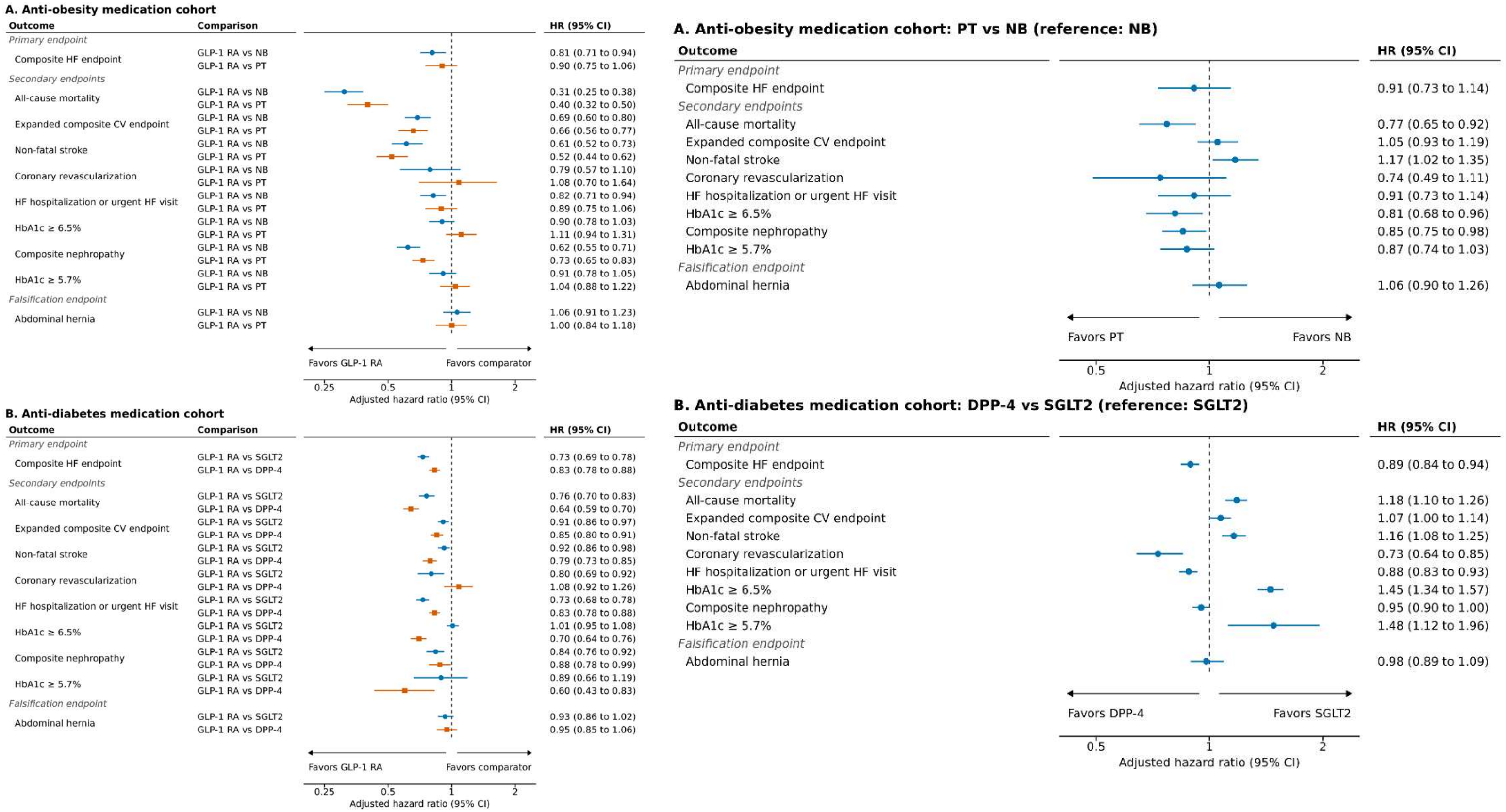
Forest plots summarizing the primary, secondary, and falsification clinical endpoints.

### Anti-Obesity Medication Cohort

**Table 2** shows crude and adjusted hazard ratios for the secondary clinical end points. **Figure 3** shows Forest plots of the overlap-weighted clinical end points. As summarized in **Table 2** and **Figure 3**, GLP-1 RA prescriptions were associated with lower risk of all-cause death, expanded composite cardiovascular event, non-fatal stroke, and composite nephropathy endpoint compared with NB and PT. Compared with NB, PT was associated with lower risks of all-cause death, HbA1c ≥ 48 mmol/mol (6.5%), and composite nephropathy, but a higher risk of non-fatal stroke. **Supplementary Table D** demonstrates the proportion of patients achieving a HbA1c reduction less than 39 mmol/mol (5.7%). At six and twelve months, GLP-1 RA prescriptions are associated with greater proportions of patients with a HbA1c less than 5.7% than those receiving NB and PT prescriptions.

### Falsification Endpoints and Contextual Measures

To assess potential residual confounding, we evaluated the negative control outcome adapted from Kruger et al, abdominal hernia, due to the biologic implausibility in associating with the study drugs and their ability to probe residual confounding by body adiposity.^5,13^ There was no association between GLP-1 RA and abdominal hernia compared with SGLT2i (owHR 0.93 [95% CI 0.86-1.02]) and DPP-4i (owHR 0.95 [95% CI 0.85-1.06]). For the abdominal hernia endpoint in the AOM cohort, there were no associations between NB (owHR 1.06 [95% CI 0.91-1.23]) and PT (owHR 1.00 [95% CI 0.84-1.18]) and GLP-1 RA. **Supplementary Figure C** demonstrates the unadjusted and overlap-weighted cumulative incidence curves for the falsification endpoint. E-values for the study endpoints are summarized in **Table 2**. In summary, E-values showed that the association between GLP-1 RA prescription was somewhat vulnerable to residual unmeasured confounding compared to SGLT2i (E value 2.08) and DPP-4i (E value 1.70). Secondary outcomes, especially all-cause mortality, showed more robust associations in both the obesity and diabetes cohorts.

## DISCUSSION

In patients with a history of HFmrEF or HFpEF receiving a GLP-1 RA or second-generation antiobesity medication in the context of obesity management, GLP-1 RA therapies were associated with lower hazards of a heart failure related event compared with bupropion-naltrexone and phentermine-topiramate. Similarly, in the population of patients with HFpEF receiving GLP-1 RA or other diabetes medications in the context of diabetes management, GLP-1 RA therapies were associated with a lower hazard of a heart failure related event compared to SGLT2i and DPP-4i. This closely aligns with evidence from randomized trials suggesting reductions in HF events and in more restricted patient populations of HFmrEF and HFpEF.^1,4,14,15^ Our study additionally found that, despite higher concurrent use of guideline-directed medical therapy for heart failure in the comparator AOM and ADM groups, patients receiving GLP-1 RA prescriptions still had lower hazards of a heart failure related event.

Several clinical trials published in the past few years, such as SELECT and SUMMIT, have shown the promise of weight loss medications in reducing major cardiovascular events. These studies expanded on the STEP-HFpEF trial that demonstrated that treatment with semaglutide 2.4mg led to larger reductions in weight loss in comparison to placebo.^15^ GLP-1 RA medications may be more effective because of the increased weight loss or due to the anti-inflammatory effects and potential cardiohepatorenal protective actions.^4,16,17^ Alternatively, the safety profile of GLP-1 RA therapy may have contributed to cardiovascular effectiveness. Phentermine, for example, is associated with elevated heart rate and DPP-4i have been shown to increase beta-adrenergic receptor sympathetic activation, which increases the risk of heart failure events with some agents in this class.^18–20^ SGLT2i medications had higher hazards of primary and secondary outcomes in comparison to patients with HFpEF prescribed GLP-1 RAs. This is likely attributed to SGLT2 inhibitor’s role as disease modifying guideline directed medical therapy for the management of HFpEF, so they are more likely prescribed to sicker patients. SGLT2i are disease modifying guideline directed medical therapy for the management of HFpEF, and they have been shown to address the diastolic dysfunction via reduced oxidative stress and inflammation and improved nitric oxide signaling.^9,21^

Overall, GLP-1 RA use was associated with more favorable outcomes across most endpoints, including the primary HF outcome, all-cause mortality, and non-fatal stroke. The results were more attenuated in the anti-diabety cohort than in the anti-obesity cohort.

### Limitations

There are limitations to this study. The study design compared first-time GLP-1 RA prescription to antiobesity and antidiabetes medications and was analyzed according to initial prescription (an observational analogue of intention-to-treat), regardless of subsequent adherence on switching.

This study does not capture the effects of long-term adherence, which may be different between the medications studied, and our results may underestimate the impact of GLP-1 RA medications with consistent adherence. Other limitations include the presence of residual confounding based on baseline heart failure severity, which is likely present for some secondary endpoints where DPP-4i were implausibly associated with reduced risks relative to SGLT2i, and healthy-user bias associated with prescription patterns of GLP-1 RA medications. Finally, the primary composite endpoint is vulnerable to misclassification due to the inclusion of heart failure hospitalization/urgent visit as a component of the endpoint, which is a less clinically definitive element than the other endpoint components.

### Conclusions

This study is the first to our knowledge to make a direct comparison to both active and inactive comparators in an aligned target trial emulation framework. By embedding benchmark results (e.g. comparing GLP-1 RA and SGLT2i respectively to the inactive negative comparator of DPP-4i) directly into our core target trial emulation framework with a novel approach to multi-group propensity score balancing with overlap weights, this study provides key information to assess risk of bias from unmeasured confounding. Furthermore, this study uses quantitative ejection fraction data both to refine the study inclusion population and to adjust for confounding by baseline cardiac function, in comparison to studies relying on claims data which lacks key information on laboratory, echocardiographic, and physical measurements. On the other hand, unlike Kruger et al., we emulate a theoretical pragmatic trial of multiple agents (i.e. all GLP-1 RA vs. all SGLT2i) instead of emulating more precisely the characteristics of a specific CVOT (e.g. SUSTAIN-6 and SURPASS-CVOT), which may introduce bias into our study.

Furthermore, our use of negative control endpoints increased confidence in the validity of our approach. Reassuringly, the second negative control outcome abdominal hernia had no significant associations.

These study results have implications for broader prescription of GLP-1 RAs in patients with HRmrFE and HFpEF. Our results support the current body of literature that supports the use of GLP-1 RAs in the prevention of worsening cardiovascular disease in patients with HFpEF. GLP-1 RA medications have promise as an additional therapeutic option for guideline-directed medical therapy for HFpEF and obesity. Additional data are needed in low BMI patient cohorts with HFpEF or those without evidence of abnormal adiposity prior to inclusion as a foundational therapy for all patients with HFpEF. In some clinical practices, clinicians have begun to integrate the medication into therapy for some patients with HFpEF.^22,23^ Our results highlight that randomized comparative effectiveness research benchmarking GLP-1 RA against SGLT2i is clearly needed, as our study results could be explained by residual unmeasured confounding. The combined effect of GLP-1 RAs with other GDMTs in HFpEF should also be evaluated to better understand the compounded role of these medications on heart failure progression and potential improvement.

## Contributor and Guarantor Information

Dr. Lusk is the study guarantor; he accepts full responsibility for the work and/or the conduct of the study, had access to the data, and controlled the decision to publish. The corresponding author attests that all listed authors meet authorship criteria and that no others meeting the criteria have been omitted.

## Copyright/License for Publication

“The Corresponding Author has the right to grant on behalf of all authors and does grant on behalf of all authors, a worldwide licence to the Publishers and its licensees in perpetuity, in all forms, formats and media (whether known now or created in the future), to i) publish, reproduce, distribute, display and store the Contribution, ii) translate the Contribution into other languages, create adaptations, reprints, include within collections and create summaries, extracts and/or, abstracts of the Contribution, iii) create any other derivative work(s) based on the Contribution, iv) to exploit all subsidiary rights in the Contribution, v) the inclusion of electronic links from the Contribution to third party material where-ever it may be located; and, vi) licence any third party to do any or all of the above."

## Funding

This work was funded by an internal grant from the Duke Clinical Research Institute, by Duke Bass Connections, and by the Duke University Office of the Provost. The sponsor(s) had no role in writing the manuscript or the decision to submit the manuscript for publication.

## Conflict of Interest Disclosure

CK: Dr. Kalapura has no disclosures.

JS: Ms. Shin has no disclosures.

RJM: Dr. Mentz discloses research support and/or honoraria from AstraZeneca, Eli Lilly, Novo Nordisk, and Pfizer.

SJG: Dr. Greene discloses research support from the American Heart Association, Amgen, AstraZeneca, Bayer, Boehringer Ingelheim, Bristol Myers Squibb, Cytokinetics, Merck, Novartis, Otsuka, Pfizer, and Sanofi; has served on advisory boards or as consultant for Amgen, AstraZeneca, Bayer, Boehringer Ingelheim, Bristol Myers Squibb, Chugai, Corcept Therapeutics, Corteria Pharmaceuticals, CSL Vifor, Cytokinetics, Idorsia, Lexicon, Lilly, Merck, Novo Nordisk, Otsuka, Roche Diagnostics, Sanofi, scPharmaceuticals, Sumitomo, Tricog Health, and Viatris

BM: Dr. Mac Grory is supported by grant K23HL161426 from the National Heart, Lung, and Blood Institute, grant 23MRFSCD1077188 from the American Heart Association, and grnt 2835124 from the Duke Office of Physician Scientist Development.

FL: Dr. Li is supported by Duke Bass Connections.

EO: Dr. O’Brien discloses compensation from Boehringer Ingelheim for consultant services.

JBL: Dr. Lusk discloses grant funding from the American Heart Association, Alzheimer’s Association, National Institute on Aging, and Duke University Office of the Provost.

## Notes

### Competing Interest Statement

The authors have declared no competing interest.

## REFERENCES

1. Packer M, Zile MR, Kramer CM, et al. Tirzepatide for Heart Failure with Preserved Ejection Fraction and Obesity. N Engl J Med. 2025;392(5):427–437. doi:10.1056/NEJMoa2410027

2. Ryan DH, Lingvay I, Colhoun HM, et al. Semaglutide Effects on Cardiovascular Outcomes in People With Overweight or Obesity (SELECT) rationale and design. Am Heart J. 2020;229:61–69. doi:10.1016/j.ahj.2020.07.008

3. Rubino DM, Greenway FL, Khalid U, et al. Effect of Weekly Subcutaneous Semaglutide vs Daily Liraglutide on Body Weight in Adults With Overweight or Obesity Without Diabetes: The STEP 8 Randomized Clinical Trial. JAMA. 2022;327(2):138–150. doi:10.1001/jama.2021.23619

4. Perkovic V, Tuttle KR, Rossing P, et al. Effects of Semaglutide on Chronic Kidney Disease in Patients with Type 2 Diabetes. N Engl J Med. 2024;391(2):109–121. doi:10.1056/NEJMoa2403347

5. Krüger N, Schneeweiss S, Fuse K, et al. Semaglutide and Tirzepatide in Patients With Heart Failure With Preserved Ejection Fraction. JAMA. 2025;334(14):1255–1266. doi:10.1001/jama.2025.14092

6. Rodriguez PJ, Goodwin Cartwright BM, Gratzl S, et al. Semaglutide vs Tirzepatide for Weight Loss in Adults With Overweight or Obesity. JAMA Intern Med. 2024;184(9):1056–1064. doi:10.1001/jamainternmed.2024.2525

7. Anker SD, Butler J, Filippatos G, et al. Empagliflozin in Heart Failure with a Preserved Ejection Fraction. N Engl J Med. 2021;385(16):1451–1461. doi:10.1056/NEJMoa2107038

8. Solomon SD, McMurray JJV, Claggett B, et al. Dapagliflozin in Heart Failure with Mildly Reduced or Preserved Ejection Fraction. N Engl J Med. 2022;387(12):1089–1098. doi:10.1056/NEJMoa2206286

9. Heidenreich PA, Bozkurt B, Aguilar D, et al. 2022 AHA/ACC/HFSA Guideline for the Management of Heart Failure: A Report of the American College of Cardiology/American Heart Association Joint Committee on Clinical Practice Guidelines. Circulation. 2022;145(18):e895-e1032. doi:10.1161/CIR.0000000000001063

10. Scirica BM, Bhatt DL, Braunwald E, et al. Saxagliptin and Cardiovascular Outcomes in Patients with Type 2 Diabetes Mellitus. N Engl J Med. 2013;369(14):1317–1326. doi:10.1056/NEJMoa1307684

11. Zhao Z, Yang C, Li F. Propensity score weighted Cox regression for survival outcomes in observational studies with multiple or factorial treatments. arXiv. Preprint posted online January 30, 2026:arXiv:2601.22572. doi:10.48550/arXiv.2601.22572

12. Marshall A, Altman DG, Holder RL, Royston P. Combining estimates of interest in prognostic modelling studies after multiple imputation: current practice and guidelines. BMC Med Res Methodol. 2009;9:57. doi:10.1186/1471-2288-9-57

13. Chuang MH, Chen JY, Wang HY, Jiang ZH, Wu VC. Clinical Outcomes of Tirzepatide or GLP-1 Receptor Agonists in Individuals With Type 2 Diabetes. JAMA Netw Open. 2024;7(8):e2427258. doi:10.1001/jamanetworkopen.2024.27258

14. Colhoun HM, Lingvay I, Brown PM, et al. Long-term kidney outcomes of semaglutide in obesity and cardiovascular disease in the SELECT trial. Nat Med. 2024;30(7):2058–2066. doi:10.1038/s41591-024-03015-5

15. Kosiborod MN, Abildstrøm SZ, Borlaug BA, et al. Semaglutide in Patients with Heart Failure with Preserved Ejection Fraction and Obesity. N Engl J Med. 2023;389(12):1069–1084. doi:10.1056/NEJMoa2306963

16. Abdelhamid M, Abdrabou MM, Faris E, Kafas SE, Hosny M, Hassan A. Glucagon-like Peptide-1 Receptor Agonists in Heart Failure: Mechanisms, Evidence and Identifying Optimal Candidates. Published online July 14, 2025. Accessed January 12, 2026. https://www.cfrjournal.com/articles/glucagon-peptide-1-receptor-agonists-heart-failure-mechanisms-evidence-and-identifying?language_content_entity=en

17. Rowlands J, Heng J, Newsholme P, Carlessi R. Pleiotropic Effects of GLP-1 and Analogs on Cell Signaling, Metabolism, and Function. Front Endocrinol. 2018;9:672. doi:10.3389/fendo.2018.00672

18. Jordan J, Astrup A, Engeli S, Narkiewicz K, Day WW, Finer N. Cardiovascular effects of phentermine and topiramate: a new drug combination for the treatment of obesity. J Hypertens. 2014;32(6):1178–1188. doi:10.1097/HJH.0000000000000145

19. Scirica BM, Bhatt DL, Braunwald E, et al. Saxagliptin and Cardiovascular Outcomes in Patients with Type 2 Diabetes Mellitus. N Engl J Med. 2013;369(14):1317–1326. doi:10.1056/NEJMoa1307684

20. Packer M. Do DPP-4 Inhibitors Cause Heart Failure Events by Promoting Adrenergically Mediated Cardiotoxicity? Circ Res. 2018;122(7):928–932. doi:10.1161/CIRCRESAHA.118.312673

21. Pandey AK, Bhatt DL, Pandey A, et al. Mechanisms of benefits of sodium-glucose cotransporter 2 inhibitors in heart failure with preserved ejection fraction. Accessed January 12, 2026. 10.1093/eurheartj/ehad389

22. Crispino SP, Nusca A, Ferro A, et al. Current and Emerging Roles of GLP1 Receptor Agonists Across the Spectrum of Left Ventricular Ejection Fraction in Heart Failure. Biomolecules. 2025;15(11):1574. doi:10.3390/biom15111574

23. Rahmani AR, Dhaliwal SK, Pastena P, Kazakov E, Jayaseelan K, Kalogeropoulos A. GLP-1 Receptor Agonists in Heart Failure. Biomolecules. 2025;15(10):1403. doi:10.3390/biom15101403

